# A Community-Based Dyadic Tai Chi with Music Program for People Living with Dementia and Their Family Caregivers: A Mixed-Methods Feasibility and Acceptability Study

**DOI:** 10.64898/2026.12.14.26370432

**Authors:** Yan Du, Byeongyeob Choi, Kylie Meyer, Sandeep K. Subramanian, Christina Smith, Cindy Robles, Zenong Yin, Penny Roberts, Junxin Li, Junhyoung Kim

**Affiliations:** School of Nursing, UT Health San Antonio, San Antonio, TX; Department of Population Health Sciences, Long School of Medicine, UT Health San Antonio, San Antonio, TX; Frances Payne Bolton School of Nursing, Case Western Reserve University, Cleveland, OH; Department of Physical Therapy, School of Health Professions, UT Health San Antonio, San Antonio, TX; WellMed Charitable Foundation, San Antonio, TX; College for Health, Community and Policy, The University of Texas at San Antonio, San Antonio, TX; School of Music, Louisiana State University, New Orleans, LA; School of Nursing, Johns Hopkins University, Baltimore, MD; Department of Health Behavior, School of Public Health, Texas A&M University

**Keywords:** mind-body exercise, nonpharmacological intervention, caregiver burden, physical function, dyadic intervention, implementation science

## Abstract

**Background:** Community-based dyadic interventions that simultaneously support people living with dementia (PLWD) and their family caregivers remain limited. This pilot study evaluated the feasibility, acceptability, participant’s responsiveness on health outcomes, and implementation-related factors of an 8-week Community-Based Dyadic Tai Chi with Music (CDTCM) program delivered through a partnership with the WellMed Charitable Foundation.

**Methods:** A mixed-methods pilot study was conducted among five dementia–caregiver dyads (PLWD: N = 5, mean age = 77 ± 7 years, caregivers: N = 5, mean age = 63 ± 7 years) recruited through the WellMed caregiver program. Participants attended eight weekly Tai Chi with Music sessions at a community senior center, supplemented by home practice videos and self-monitoring using Fitbit fitness tracker. Feasibility outcomes included recruitment, enrollment, retention, attendance, home practice, and wearable device engagement. Health outcomes were collected in PLWDs and caregivers at baseline and posttest to evaluate their responsiveness to the intervention. Semi-structured interviews were conducted following the intervention and analyzed using a hybrid inductive-deductive thematic analysis. Themes were developed inductively and subsequently mapped to the Consolidated Framework for Implementation Research (CFIR).

**Results:** Of seven dyads initially referred through the community partner, five eligible dyads enrolled within one week, demonstrating the feasibility and efficacy of community-partner–based recruitment. All participants completed the posttest assessments (100% retention), and no intervention-related adverse events occurred. Overall attendance was 65%, with higher attendance among dyads involving PLWD with mild-to-moderate dementia (79.2%). Exploratory outcomes showed favorable descriptive changes in short physical performance battery (SPPB: 6.6 to 8.2) and fall efficacy scale (FES: 34.2 to 19.4) among PLWD. Among caregivers, SPPB scores increased from 11.0 to 11.8 and exercise self-efficacy from 59.6 to 73.8; other health and psychosocial measures showed variable changes. Findings from the interviews revealed favorable intervention experiences while identifying movement complexity, health-related interruptions, competing caregiving demands, and home-practice challenges as engagement barriers. Participants recommended simplified movements, repeated instruction, and longer, more flexible programs that allow dyads to resume participation following health-related interruptions.

**Conclusions: Community based** Tai Chi with Music demonstrated promising feasibility and fidelity of implementation and was generally well received, although sustained participation varied. Findings highlight the need for dementia-sensitive instruction, individualized support, and flexible program duration and delivery to accommodate health-related interruptions. Future research may explore tailored dyadic, PLWD-focused, and caregiver-focused formats to address differing cognitive abilities and caregiving needs.

## Introduction

Dementia, a syndrome characterized by cognitive decline that interferes with daily functioning, is a growing public health challenge affecting both people living with dementia (PLWD) and their family caregivers. More than 57 million people worldwide were living with dementia in 2021, and this number is projected to nearly triple by 2050.^1^ In the United States, the annual number of new dementia cases is projected to increase from approximately 514,000 in 2020 to 1 million in 2060.^2^ PLWD experience progressive declines in cognition, mobility, balance, executive function, and activities of daily living, which often contribute to reduced physical activity, increased sedentary behavior, falls, frailty, hospitalization, and loss of independence. ^3–10^ These challenges increase reliance on family caregivers and highlight the need for accessible nonpharmacological interventions that support health and well-being within the dementia care dyad.

Family caregivers, most commonly spouses and adult children, play a critical role in supporting PLWD and enabling them to remain in their homes. However, prolonged caregiving imposes substantial physical, emotional, social, and financial burdens, including chronic stress, anxiety, depression, poor sleep, reduced physical activity, and declining overall health.^11,12^ Caregivers often neglect their own preventive health behaviors as caregiving responsibilities take priority.^12,13^ Given the interconnected health and well-being of PLWD and their family caregivers, there is a growing need for accessible, scalable dyadic interventions that promote physical function, emotional well-being, and quality of life for both members of the dyad.^14,15^

Regular physical activity is increasingly recognized as an important component of dementia care. Accumulating evidence suggests that appropriately designed physical activity programs may improve balance, mobility, functional capacity, mood, and quality of life while potentially slowing functional decline in PLWD.^16,17^ For caregivers, participation in physical activity has been associated with reduced perceived stress, improved psychological well-being, and better physical health.^15,18^ Interventions that allow caregivers and care recipients to exercise together may provide additional benefits by strengthening interpersonal relationships, promoting mutual encouragement, and creating enjoyable shared experiences that extend beyond disease management.^14,15,18^ However, maintaining regular exercise participation among PLWD remains challenging because of cognitive impairment, transportation barriers, caregiver availability, and limited community programs designed specifically for dementia care dyads.^10,19^

Tai Chi is a low-impact mind-body exercise that integrates slow, coordinated movements with controlled breathing and mindfulness.^20^ Tai Chi’s adaptable nature makes it suitable for older adults with varying levels of physical abilities.^20,21^ ^22–25^ Nevertheless, sustaining engagement remains a challenge, particularly for individuals with cognitive impairment who often require repeated instruction, simplified movement sequences, and caregiver support.^26–29^ Evidence suggests that Tai Chi may improve cognitive function among older adults with cognitive impairment, although findings across health outcomes remain inconsistent. Meta-analyses involving individuals with mild cognitive impairment (MCI) or dementia have reported small-to-moderate improvements in global cognition (Hedges’ g = 0.35; standardized mean difference [SMD] = 0.41) and executive function (SMD = 0.33).^30,31^ Among PLWD, a meta-analysis of seven randomized controlled trials (N = 616) found modest cognitive benefits (SMD = 0.27).^20^

Studies of dyadic Tai Chi involving PLWD and family caregivers have similarly demonstrated promising feasibility but mixed clinical outcomes. A 16-week Positive Emotion–Motivated Tai Chi study involving 22 dyads reported 86.4% intervention completion and significant improvements in standing balance among PLWD.^32^ Another 16-week simplified Tai Chi program involving 26 dyads demonstrated high session attendance (81%), positive engagement, and trends toward improved motor performance among PLWD, but with a high attrition rate of 38% in the Tai Chi group.^33^ In the 20-week Tai Chi for People With Dementia (TACIT) randomized controlled trial involving 85 dyads, PLWD in the Tai Chi group demonstrated significantly better quality of life and potentially fewer falls than those receiving usual care, although mobility did not significantly improve..^34^ Notably, caregivers in the Tai Chi group had worse mobility outcomes, highlighting the importance of assessing both members of the dyad.^34^ Collectively, these studies suggest that dyadic Tai Chi is feasible and potentially beneficial, but questions remain regarding how to optimize intervention delivery, sustain participation, and promote health benefits for both members of the dyad.

Qualitative studies have identified enjoyment, social interaction, and caregiver encouragement as facilitators of participation.^27,33^ In contrast, health-related interruptions, the health and mood of PLWD, and low self-efficacy in performing the movements hinder attendance and home practice.^26,27,33^ A 2026 scoping review of 20 dyadic Tai Chi studies found that caregiver roles were often poorly defined, and only 40% of studies targeted the dyad as the unit of intervention outcome.^35^ Furthermore, evidence on feasibility and adaptation for PLWD with moderate-to-severe cognitive impairment remains limited, and caregivers’ own physical and psychosocial outcomes have received inconsistent attention.^32,34,35^ These findings underscore the need for community-based dyadic interventions that systematically examine participation barriers, assess outcomes for both dyad members, and identify practical adaptations for varying levels of cognitive impairment.

Music may provide an additional strategy for enhancing engagement in Tai Chi. Music-based interventions have been used in dementia care to support emotional well-being, stimulate memory, reduce anxiety, and facilitate participation in therapeutic activities.^36^ Music may provide an additional strategy for enhancing engagement in Tai Chi. Music-based interventions have been used in dementia care to support emotional well-being, stimulate memory, reduce anxiety, and facilitate participation in therapeutic activities.³ Music cues may also support movement coordination, enjoyment, motivation, and social interaction.^21,37–42^ Incorporating music into Tai Chi may therefore enhance the exercise experience and support participation.^21,37,43,44^ Although Tai Chi combined with music has shown promising cognitive outcomes among older adults with MCI,^21^ evidence regarding its feasibility and acceptability among dementia–caregiver dyads remains limited. Moreover, little is known about how music, home practice resources, and wearable self-monitoring can be integrated into community-based dyadic Tai Chi programs or how contextual and participant-level factors influence their implementation.

Therefore, the purpose of this pilot study was to evaluate the feasibility and acceptability of an 8-week community-based Tai Chi with Music program for PLWD and their family caregivers using a mixed-methods design. Quantitative objectives were to: 1) examine recruitment, enrollment, retention, attendance, intervention fidelity, assessment completion, and adverse events, and 2) assess preliminary health related outcomes. Qualitative interviews explored participant experiences, perceived benefits, barriers to participation, and recommendations for program improvement. We further integrated quantitative and qualitative findings to identify implementation factors that may inform the design and delivery of future community-based mind-body interventions for dementia care dyads.

## Methods

### Study Design

We conducted a community-based, mixed methods pilot study to evaluate the feasibility, acceptability, and preliminary health outcomes of an 8-week Community-Based Dyadic Tai Chi with Music (CDTM) Program for PLWD and their family caregivers (Figure 1). Quantitative and qualitative data were collected and integrated during interpretation to provide a comprehensive understanding of intervention implementation and participant experiences. The UT Health San Antonio Institute of Review Board approved the study (protocol number: 22-541H), and written consent was obtained directly from participants or, for care recipients with diminished capacity, from family caregivers acting as surrogates.

**Figure 1.**
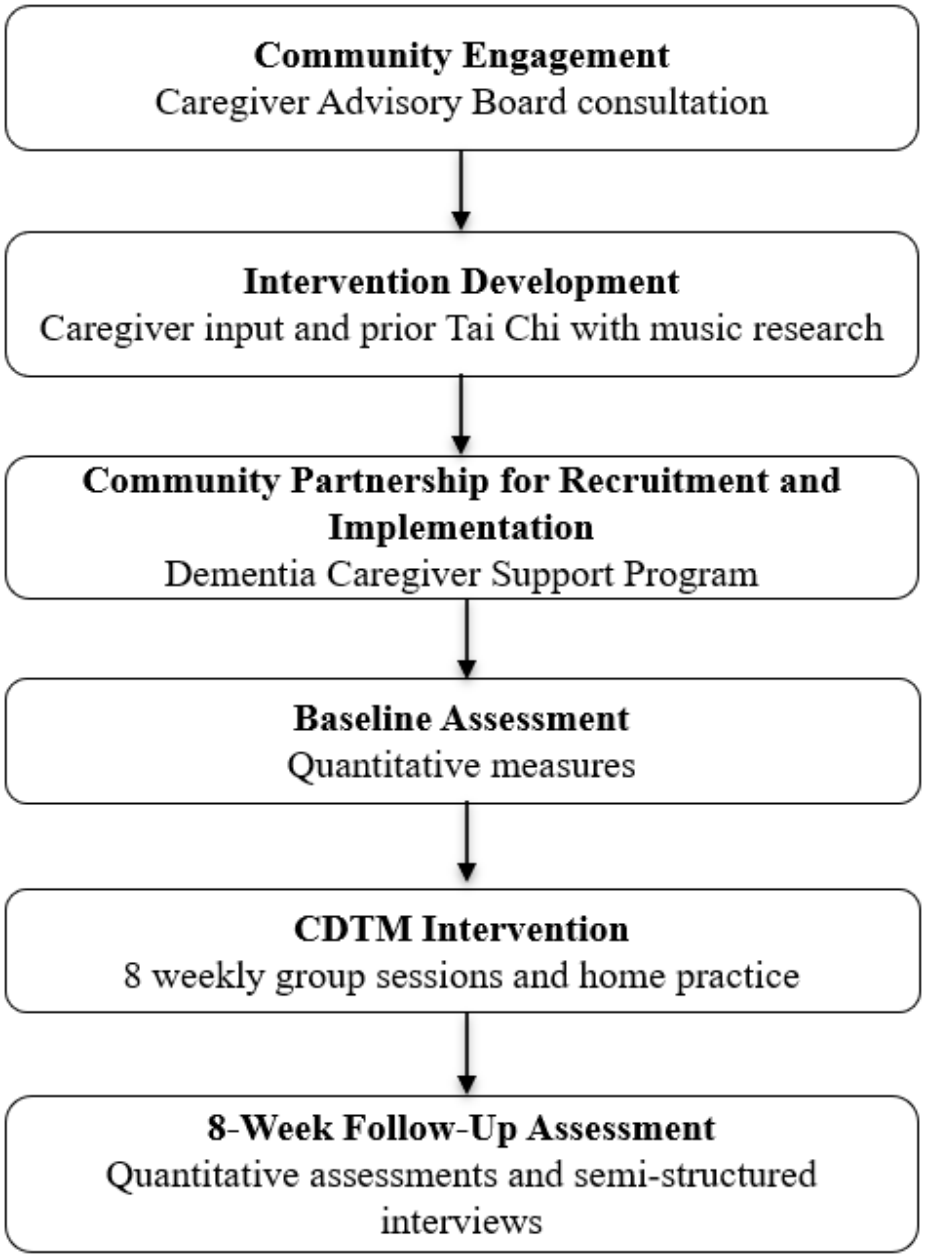
Community-engaged development and study procedures of the Community-Based Dyadic Tai Chi with Music (CDTM) pilot study.

### Community Engagement and Partnership

Community engagement and partnership in this study were conceptually guided by the Social Ecological Model (SEM), which recognizes that participation in health-promoting behaviors is influenced by interactions across multiple ecological levels.^45^ Community engagement and partnership in this study were conceptually guided by the Social Ecological Model (SEM), which recognizes that participation in health-promoting behaviors is influenced by interactions across multiple ecological levels. ¹ The CDTM program addressed four ecological levels: individual (engagement in physical activity), interpersonal (caregiver support and peer interaction), organizational (integration of the intervention into an existing community service setting), and community (partnership with a community organization serving dementia care dyads). The SEM also informed the development of the semi-structured interview guide to explore multilevel barriers and facilitators to intervention participation.

Initial community engagement involved consultation with family caregivers serving on the Caregiver Advisory Board of the community–academic Caring for Caregivers program. . During a regularly scheduled advisory board meeting, faculty members presented their research and engaged caregivers in discussions about their needs and recommendations. These discussions, together with the research team’s prior work on Tai Chi with Music among older adults,^43,44,46,47^ informed the adaptation of the intervention for PLWD and their family caregivers.

Following this initial community engagement, the research team established a community–academic partnership with the Caregiver Program Operations of the WellMed Charitable Foundation, a community organization providing support and services for older adults and family caregivers. The pilot intervention was implemented at a local community-based senior center, where the WellMed Charitable Foundation provides community-based services for persons living with dementia and their caregivers. The center routinely offers fitness classes, caregiver support services, evidence-based educational programs, health screenings, and social services, providing an established community setting for intervention implementation.^48^

The community partner actively contributed to intervention planning by providing recommendations regarding session duration, scheduling, exercise space, and participant needs to ensure compatibility with existing community services and the needs of dementia care dyads. The partner also facilitated recruitment by identifying potentially eligible dyads and obtaining permission for the research team to contact interested individuals, and supported implementation by coordinating facility access and program logistics. The research team was responsible for screening, eligibility determination, enrollment, informed consent, data collection, and intervention development and delivery. This community-engaged approach leveraged existing community resources and expertise to enhance intervention relevance, feasibility, accessibility, and potential sustainability in community settings.

### Participants

Participants consisted of community-dwelling dementia care dyads, with each dyad including one person living with dementia and one family caregiver. Potential participants referred by the community partner were contacted by the research team to determine study eligibility. Because this pilot intervention was delivered in a small-group format, convenience sampling was used based on available exercise space, with a planned enrollment of five dyads (10 participants).

Eligibility criteria for PLWD included: 1) age ≥60 years; 2) a self- or caregiver-reported diagnosis of mild-to-moderate ADRD or a Mini-Mental State Examination (MMSE) score ≥10; 3) ability to walk without assistance; and 4) ability to speak and understand English. Caregiver eligibility criteria included: 1) age ≥18 years; 2) being a self-reported informal/family caregiver (e.g., spouse, child, friend, relative, or neighbor) of an eligible PLWD; 3) living with the PLWD or within 25 miles and being able to visit 2–3 times per week; 4) ability to assist with data collection if needed; 5) ability to walk without assistance; and 6) ability to speak and understand English. Exclusion criteria included: 1) inability of either the person living with ADRD or the caregiver to provide written consent; and 2) severe health conditions of either the PLWD or caregiver that could inhibit study participation, as self-/caregiver-reported or determined by the investigators.

Seven dyads were initially referred by the community partner during the recruitment period, of whom five eligible dyads were enrolled. Additional dyads expressed interest after enrollment was completed and were informed that they might be contacted for future studies. Cognitive function was assessed at baseline using the MMSE. Although two enrolled participants had scores consistent with severe cognitive impairment, they were retained because they met the initial eligibility criterion based on caregiver-reported dementia stage and had no safety concerns, consistent with the study’s feasibility focus on intervention delivery across a range of cognitive impairment.

### Community-Based Dyadic Tai Chi with Music (CDTM) Program

The research team offered eight approximately 60-minute group sessions over eight weeks, with one session per week. Dementia care dyads were encouraged to attend sessions whenever possible. The CDTM program incorporated a simplified 9-form Yang-style Tai Chi program adapted from the traditional 24-form Yang style,^44^ music, and dyadic participation to promote safe and enjoyable community-based exercise. The simplified Tai Chi program emphasized slow, coordinated movements, weight shifting, postural alignment, controlled breathing, balance, and mindful movement to accommodate the varying physical and cognitive abilities of PLWD and their family caregivers.

Music selection and use were informed by our prior studies,^43,49^ and developed in consultation with a board-certified music therapist (author PR) with more than 20 years of experience working with older adults, including those living with dementia. During instruction, different low-volume, relaxing background music was used to create a calm environment while minimizing interference with verbal instruction. During practice of previously learned Tai Chi forms, the same recorded instrumental piece was consistently used to promote familiarity with the practice routine and serve as an auditory cue to facilitate recall of learned movements and sequences. The practice music was played asynchronously and was not synchronized to specific movements.

Each session followed a standardized structure consisting of warm-up, Tai Chi Walk, basic arm movements, review of previously learned movements and forms, instruction and practice of new forms, cool-down, and opportunities for dyadic interaction (Table 1). During the first session, participants received an introduction to Tai Chi principles, potential health benefits, safety procedures, and recommendations for home practice, along with printed educational materials. For home practice, instructional videos were accessible through both web links and QR codes, which were provided to caregivers in printed materials and via email. Subsequent sessions emphasized progressive learning and reinforcement of previously learned movements.

**Table 1.** Components of the Community-Based Dyadic Tai Chi with Music Intervention.

| **Component** | **Description** | **Purpose/Progression** |
|---|---|---|
| **In-person** |  |  |
| 1. Warm-up | Gentle stretching to prepare participants for Tai Chi practice | Promote physical readiness and safe participation |
| 2. Tai Chi Walking | Practice of basic Tai Chi stepping and weight shifting | Reinforce balance, weight transfer, and coordinated movement |
| 3. Basic arm movements | Practice of foundational upper-extremity movements | Develop familiarity with movement patterns used in Tai Chi forms |
| 4. Review and practice of learned forms | Repeat practice of previously introduced movements and forms with the same recorded music | Reinforce learning, familiarity, and retention |
| 5. New Tai Chi forms | Gradual introduction and practice of new Tai Chi forms | Progressively build the Tai Chi sequence while minimizing cognitive demands |
| 6. Cool-down | Gentle cool-down activities | Facilitate transition from practice and session completion |
| 7. Dyadic interaction | Opportunities for people living with dementia and caregivers to practice and interact together | Encourage engagement and dyadic participation |
| **Home practice** | Practice using study-developed instructional videos at least twice weekly | Reinforce learned movements and support continued practice between group sessions |

The in-person intervention was led by a Tai Chi practitioner, whose training included formal university-based instruction in traditional Chinese exercise as part of the physical education curriculum, followed by continued training with recognized and experienced Tai Chi masters in China. She has extensive experience teaching Tai Chi in community settings and delivering Tai Chi interventions in research studies. A trained community health worker assisted with each session by monitoring participant safety, providing individualized assistance, documenting implementation observations, and supporting participant engagement. Participants were encouraged to practice Tai Chi at home between classes using instructional videos developed by the study team.

Beginning in week 3, both members of each dyad were provided with Fitbit fitness trackers to support self-monitoring of daily physical activity and increase awareness of their activity levels outside the structured intervention sessions. Family caregivers received instructions on device setup, proper placement and wear, charging, syncing, and monitoring daily physical activity, as well as how to assist PLWD with device use as needed. Fitbit introduction was delayed until week 3 to minimize participant burden during the initial phase of the study. The trackers served as supplementary behavioral support tools rather than core components of the Tai Chi intervention.

### Quantitative Data Collection

A study team-developed questionnaire was used to collect demographic and study-related information, including caregiver relationship, dementia stage, and other participant characteristics.

Feasibility outcomes included recruitment, enrollment, retention, attendance, intervention fidelity, assessment completion, home practice adherence, and adverse events. Attendance was recorded for each intervention session. Intervention fidelity was assessed by documenting completion of all planned intervention sessions according to the study protocol. Adverse events were monitored throughout the intervention.

Health-related outcome measures, including objective assessments and self-reported, were collected at baseline and immediately following the 8-week intervention to assess data collection and provide preliminary estimates of health and lifestyle changes, such as physical function and caregiver stress.

Specifically, for both PLWD and family caregivers, the following objective data was collected. Fasting blood samples were collected for inflammation marker assessments, the Tekscan Strideway^TM^ was used to assess gait measures (velocity, step and stride length), short physical performance battery (SPPB) was used to assess physical function.^50^ Results of inflammation marker and gait measures using the Tekscan Strideway^TM^ are not reported here. Weight and height were measured using calibrated scales, and BMI was calculated using weight (kg)/height^2^ (cm). Heart rate and blood pressure were measured using an automated blood pressure monitor (DINAMAP, GE Healthcare, Chicago, IL, USA).

Self/proxy-reported measures were administered to assess psychosocial, behavioral, cognitive, functional, and quality-of-life outcomes. For PLWD, measures included basic and instrumental activities of daily living (ADL and IADL),^51,52^ the Healthy Eating Assessment,^53^ Mini-Mental State Examination (MMSE),^54^ and Quality of Life in Alzheimer’s Disease (QOL-AD).^55^ Both the participant/self-report and family/proxy versions of the QOL-AD were administered. The QOL-AD assesses 13 domains of quality of life and was completed from both the participant and family caregiver perspectives. Community health workers (CHWs) assessed PLWD engagement during intervention sessions at weeks 2, 4, and 8 using the Engagement of a Person with Dementia Scale (EPWDS).^56^

For caregivers, measures included the Falls Efficacy Scale–International (FES-I),^57^ Healthy Eating Assessment, ^53^ Self-Efficacy for Exercise (SEE) Scale,^58^ Patient Health Questionnaire-9 (PHQ-9) for depressive symptoms,^59^ the 10-item Burden Scale for Family Caregivers–short version (BSFC-s),^60^ and the 12-item Short Form Health Survey (SF-12) for health-related quality of life.^61^

### Qualitative Data Collection

Semi-structured interviews were conducted following completion of the 8-week intervention to explore participant experiences with the intervention. The interview guide was developed using the SEM to examine influences on participation at multiple ecological levels,^62^ including individual experiences, caregiver relationships, peer interaction, community context, and program implementation.

Interview topics included perceived personal and dyads benefits and challenges; experiences with the intervention; barriers and facilitators to participation from factors of each level of the SEM; perceptions of the music component; home practice experiences; experiences using Fitbit fitness trackers for physical activity self-monitoring, including perceived usefulness and challenges; and recommendations for program improvement and future implementation.

Interview procedures were adapted, according to participant’s preferences and cognitive status to maximize meaningful participation while minimizing participant burden. For the two participants with severe dementia, only family caregivers were interviewed with PLWD present. Two dyads consisting of people with mild dementia and their caregivers were interviewed separately. The remaining dyads elected to participate in joint caregiver–care recipient interviews according to their personal preferences. Interviews lasted approximately 30 minutes, were audio-recorded with participant permission, transcribed verbatim, and de-identified prior to analysis.

### Quantitative Analysis

Quantitative data were analyzed using descriptive statistics to summarize participant characteristics, feasibility outcomes, attendance, and preliminary health outcomes. Categorical variables were summarized using frequencies and percentages. Continuous variables were summarized using means and standard deviations or medians and ranges, as appropriate. Effect sizes were estimated using Cohen’s d. Given the exploratory nature of this pilot study and the small sample size, analyses focused primarily on estimation of feasibility parameters and preliminary outcome trends rather than formal hypothesis testing.

### Qualitative Analysis

Interview transcripts were analyzed using a thematic analysis approach.^63^ Two members of the research team (YD, MS) independently reviewed the transcripts and conducted inductive open coding to identify meaningful units of text and develop an initial codebook grounded in participants’ experiences. Coding discrepancies were discussed and resolved through consensus, and related codes were iteratively grouped into broader themes. Subsequently, the identified themes were mapped to relevant constructs across the five domains of the updated Consolidated Framework for Implementation Research (CFIR), which includes five domains: Innovation (intervention characteristics), Outer Setting (external contextual factors), Inner Setting (organizational context), Individuals (characteristics of those involved), and Implementation Process (activities and strategies supporting implementation).^64^ This framework-guided mapping was used to organize qualitative findings, while themes not adequately captured by CFIR were retained as additional inductive findings.

### Mixed Methods Integration

A convergent mixed methods approach was used to integrate quantitative and qualitative findings. Integration focused on intervention participation, adherence, acceptability, and perceived health benefits. Specifically, quantitative findings on session attendance, home practice, and Fitbit use were examined alongside qualitative themes to identify barriers and facilitators to intervention participation and adherence. Preliminary quantitative health outcomes were compared with participants’ perceived physical and psychosocial benefits. to identify convergence, complementarity, and explanation.

## Results

### Participant Recruitment and Flow

Seven dementia care dyads were referred to the academic study team by the Caregiver Program Operations of the WellMed Charitable Foundation. Five dyads met eligibility criteria and enrolled in the study within one week of referral. Additional potentially eligible dyads identified through multiple referral sources were not enrolled because the planned sample size had already been reached. All enrolled dyads completed the 8-week intervention and post-intervention assessments, resulting in 100% retention.

Five dementia care dyads (N = 10 participants) participated in the study (Table 2.). Caregivers had a mean age of 65±7 years (Range: 56–68), and persons living with dementia had a mean age of 80±7 years (Range: 73–81). Sixty percent of caregivers and care recipients were female. Caregiver relationships included spouses (n = 3) and adult children (n = 2). Two care recipients had mild dementia, one had moderate dementia, and two had severe dementia based on MMSE. Most caregivers (60%) had graduate degrees, and most participants were retired.

**Table 2.**
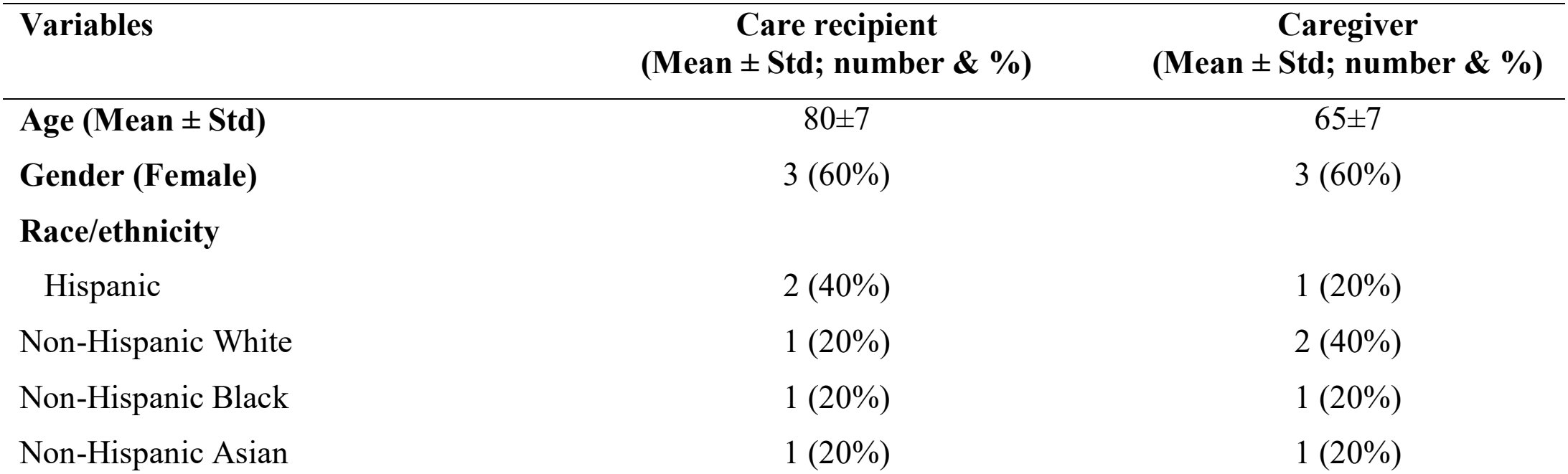
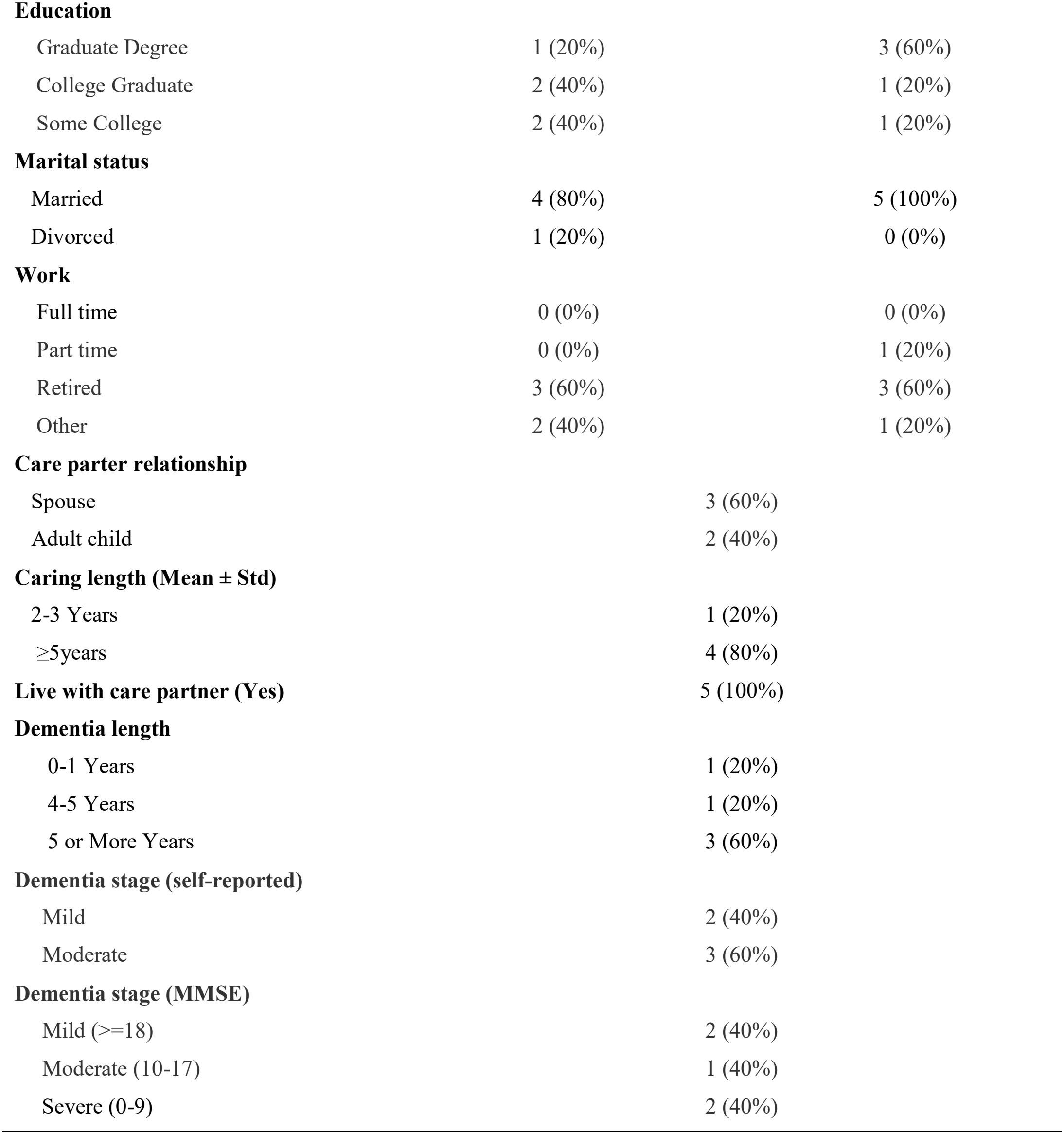
Sample characteristics.

### Feasibility Outcomes

#### Recruitment and Retention

The WellMed Charitable Foundation community partnership facilitated rapid recruitment. Five dyads were enrolled within one week, demonstrating the feasibility of recruiting participants through an established community caregiver program. All five dyads completed the intervention and post-intervention assessments (100% retention).

#### Attendance

Eight weekly intervention sessions were delivered as scheduled. Attendance averaged 65% across participants (26 of 40 possible participant-session attendances). Individual attendance ranged from 37.5% to 100% *(Table 3.)*. Participants with mild dementia demonstrated the highest attendance (87.5-100%), whereas attendance was lower among participants with more advanced cognitive impairment (37.5-50%). Most missed sessions (78.6%) were due to health-related reasons, including health conditions and medical appointments, none of which were related to the intervention. The remaining absences were due to receiving care or personal activities.

**Table 3.** Intervention Attendance by Dementia Severity and Caregiver Relationship (N = 5 Dyads).

| **Dementia stage** | **Caregiver relationship** | **Sessions attended** | **Attendance (%)** |
|---|---|---|---|
| Severe | Spouse | 4/8 | 50 |
| Severe | Spouse | 3/8 | 37.5 |
| Mild | Spouse | 4/8 | 50 |
| Moderate | Adult child | 7/8 | 87.5 |
| Mild | Adult child | 8/8 | 100 |
| Overall |  | 26/40 | 65 |

Note. Dementia severity was classified using the Mini-Mental State Examination (MMSE). Commonly used cutoffs are mild (MMSE 21–24), moderate (MMSE 10–20), and severe (MMSE 0–9).

#### Home Practice and Fitbit Self-monitoring

Home practice and Fitbit self-monitoring varied across dyads (Table 4,). Two dyads submitted home practice logs documenting 13 and 18 days of joint practice, with sessions lasting 15–60 minutes. Qualitative interviews indicated limited home practice among two dyads involving participants with severe dementia, while another dyad reported practicing without maintaining logs.

**Table 4.** Home Practice Engagement and Fitbit Self-Monitoring Among Dementia Care Dyads (N = 5).

| **Indicator** | **Findings** |
|---|---|
| **Home practice** |  |
| Dyads submitting home practice logs | 2/5 (40%) |
| Documented home practice | 13 and 18 days |
| Documented practice duration | 15–60 minutes |
| Dyads reporting home practice without logs | 1/5 (20%) |
| Dyads reporting limited home practice | 2/5 (40%) |
| **Fitbit self-monitoring** |  |
| Dyads with Fitbit data for both members | 2/5 (40%) |
| Dyads with Fitbit data for caregiver only | 2/5 (40%) |
| Dyads not initiating Fitbit use | 1/5 (20%) |

Note. Home practice was assessed using participant-submitted logs and post-intervention interviews. Documented practice frequency and duration reflect data from the two dyads that submitted logs. Fitbit devices were introduced in Week 3, allowing up to six weeks of activity monitoring.

Fitbit trackers were introduced in Week 3. During the six-week monitoring period, both members of two dyads demonstrated relatively consistent activity tracking, while only caregivers contributed data in two other dyads. One dyad did not initiate Fitbit use due to health circumstances unrelated to the study.

Notably, the two dyads with documented home practice also demonstrated consistent Fitbit tracking by both members. These patterns suggest variability in home practice engagement and wearable monitoring across dyads, although the small sample limits interpretation.

### Exploratory Health Outcomes

#### People Living with Dementia

Descriptive pre-post changes were examined to characterize potential trends and inform outcome selection for future studies (Table 5). Among PLWD, physical function measures showed favorable changes, including SPPB scores (6.6±2.9 to 8.2±3.6), while fear of falling decreased (34.2±18.8 to 19.4±2.2). Other outcomes showed relatively small or variable changes.

**Table 5.** Health Outcomes Among People Living with Dementia at Baseline and 8-Week Follow-Up.

| **Outcome** | Baseline<br>Mean (SD) | 8 Weeks<br>Mean (SD) | Change<br>Mean (SD) | Effect Size |
|---|---|---|---|---|
| BMI | 25.1 (4.6) | 25.4 (4.0) | 0.3 (0.8) | 0.4 |
| SPPB | 6.6 (2.9) | 8.2 (3.6) | 1.6 (1.1) | 1.4 |
| Balance | 2.4 (1.5) | 3.0 (1.7) | 0.6 (0.9) | 0.7 |
| Chair Stand | 2.0 (1.2) | 2.2 (0.8) | 0.2 (1.1) | 0.2 |
| Gait Speed | 2.2 (0.8) | 3.0 (1.2) | 0.8 (0.5) | 1.8 |
| ADL | 3.8 (1.1) | 3.6 (1.1) | −0.2 (0.8) | −0.2 |
| IADL | 4.0 (3.1) | 4.0 (3.4) | 0.0 (0.7) | 0.0 |
| SBP | 135.4 (25.4) | 137.6 (17.3) | 2.2 (13.8) | 0.2 |
| DBP | 65.8 (8.6) | 56.4 (28.8) | −9.4 (27.4) | −0.3 |
| HR | 72.6 (6.7) | 68.4 (7.1) | −4.2 (7.8) | −0.5 |
| MMSE | 15.6 (11.9) | 16.2 (12.6) | 0.6 (2.6) | 0.2 |
| QOL-AD (Family Report) | 31.4 (6.9) | 31.4 (5.5) | 0.0 (5.9) | 0.0 |
| QOL-AD (Self-Report) | 35.8 (6.9) | 37.0 (8.1) | 1.2 (2.6) | 0.5 |
| FES-I | 34.2 (18.8) | 19.4 (2.2) | −14.8 (18.5) | −0.8 |
| HEA | 35.2 (5.2) | 37.4 (3.6) | 2.2 (2.4) | 0.9 |

Note. ADL = Activities of Daily Living; BMI = Body Mass Index; DBP = Diastolic Blood Pressure; FES-I = Falls Efficacy Scale–International; HEA = Healthy Eating Assessment; HR = Heart Rate; IADL = Instrumental Activities of Daily Living; MMSE = Mini-Mental State Examination; QOL-AD = Quality of Life in Alzheimer's Disease; SBP = Systolic Blood Pressure; SPPB = Short Physical Performance Battery.

#### Family Caregivers

Among caregivers (Table 6), SPPB scores (11.0±1.0 to 11.8±0.5) and exercise self-efficacy (59.6±27.9 to 73.8±14.0) increased, while changes across other health and psychosocial measures were mixed. Given the small uncontrolled sample, these findings are descriptive and were not intended to assess intervention effects.

**Table 6.** Health Outcomes Among Caregivers at Baseline and 8-Week Follow-Up.

| **Characteristic** | Baseline<br>Mean (SD) | 8 Weeks<br>Mean (SD) | Change<br>Mean (SD) | Effect Size |
|---|---|---|---|---|
| BMI | 29.5 (6.7) | 29.1 (6.4) | 0.6 (6.3) | 0.4 |
| SPPB | 11.0 (1.0) | 11.8 (0.5) | 0.8 (0.8) | 1.0 |
| Balance | 4.0 (0.0) | 4.0 (0.0) | 0.0 (0.0) | — |
| Chair Stand | 3.0 (1.0) | 3.6 (0.9) | 0.6 (0.9) | 0.7 |
| Gait Speed | 4.0 (0.0) | 3.8 (0.5) | −0.2 (0.5) | −0.5 |
| SBP | 136.6 (15.3) | 132.8 (18.4) | −3.8 (6.9) | −0.6 |
| DBP | 75.2 (8.2) | 79.6 (11.3) | 4.4 (4.6) | 1.0 |
| HR | 70.2 (3.1) | 69.8 (7.1) | −0.4 (4.9) | −0.1 |
| CD | 13.2 (6.6) | 12.4 (8.0) | −0.8 (1.6) | −0.5 |
| DS | 4.4 (4.7) | 6.8 (5.1) | 2.4 (5.1) | 0.5 |
| SF-12 HS | 40.4 (2.4) | 40.6 (2.3) | 0.2 (1.9) | 0.1 |
| FES-I | 16.6 (1.3) | 18.8 (2.2) | 2.2 (1.3) | 1.7 |
| HEA | 37.6 (4.1) | 35.4 (5.6) | −2.2 (1.6) | −1.3 |
| SEE | 59.6 (27.9) | 73.8 (14.0) | 14.2 (16.3) | 0.9 |

Note. BMI = Body Mass Index; DBP = Diastolic Blood Pressure; FES-I = Falls Efficacy Scale–International; HEA = Healthy Eating Assessment; HR = Heart Rate; SBP = Systolic Blood Pressure; SEE = Self-Efficacy for Exercise; SF-12 = 12-Item Short Form Health Survey; SPPB = Short Physical Performance Battery. CD, DS, and HS should be defined according to the instruments administered.

### Qualitative Findings

Analysis of post-intervention interviews identified barriers and facilitators across five domains of the five CFIR domains (Table 7.).^64^ Participants generally expressed favorable perceptions of the CBDTC intervention, while identifying challenges related to dementia severity, caregiver responsibilities, and intervention delivery. One additional cross-cutting theme emerged: *Dyadic Participation and Social Connectedness*, emerged across multiple domains.

**Table 7.** Qualitative Findings Organized by CFIR Domains.

| **CFIR domain** | **Construct / subtheme** | **Illustrative codes** |
|---|---|---|
| Innovation | Design: Music and instructional materials supported learning and engagement | Music as movement cue; relaxation during practice; instructor demonstrations; step-by-step explanations; home practice videos; different viewing angles |
|  | Complexity and Adaptability: Cognitive and motor challenges required tailored instructional approaches to support learning and participation | Difficulty remembering movement sequences; challenges coordinating upper- and lower-body movements; left–right confusion; difficulty following multiple movements; slower progression; repeated demonstrations; simplified sequences; adaptations to cognitive and physical abilities |
|  | Fitbit Usability: Wearable monitoring provided feedback but presented practical challenges | Tracking steps, heart rate, and sleep; charging difficulties; inconsistent wearing; uncertainty interpreting measurements |
| Outer Setting | Local Conditions: Community accessibility influenced participation | Transportation distance; accessibility of the community-based intervention location |
|  | Partnerships and Connections: Community connections offered opportunities for intervention reach and awareness | Access through community organizations; public service announcements; informal social media outreach; dementia awareness and stigma reduction |
| Inner Setting | Compatibility and Available Resources: The community venue and instructional resources shaped delivery | Comfortable senior center environment; adequate exercise space; individualized instructional assistance; home practice videos |
|  | Supportive Learning Environment: Instructor assistance and group interactions facilitated learning | Instructor demonstrations; individualized feedback and assistance; learning alongside others; supportive group interaction |
| Individuals | Perceived Physical and Psychological Benefits: Participants described favorable experiences | Perceived improvements in balance, breathing, relaxation, concentration, and emotional well-being |
|  | Need and Capability: Cognitive and physical abilities influenced engagement | Memory difficulties; need for cueing; difficulty following instructions independently; varying assistance needs; caregiving responsibilities |
|  | Motivation: Perceived benefits and activity feedback encouraged participation | Improved balance and mobility; perceived relaxation; interest in continuing Tai Chi; Fitbit step feedback encouraging activity |
|  | Opportunity: Competing demands affected participation and home practice | Caregiving demands; fatigue; health conditions; limited shared practice time; dependence on caregiver availability |
| Implementation Process | Engaging: Caregiver involvement and instructional support facilitated participation | Caregiver encouragement; shared exercise; assistance initiating and following movements; family involvement; instructor support |
|  | Reflecting and Evaluating: Participants identified strategies for future delivery | Longer program; more frequent sessions; additional repetition; simplified instruction; individualized assistance; improved video presentation; continued home practice resources |
| Cross-Cutting Theme | Dyadic Participation and Social Connectedness: Shared participation supported engagement while creating competing demands | Shared activities; caregiver assistance; mutual encouragement; caregiver difficulty focusing on own exercise; preference for flexible dyadic arrangements; connection with families facing similar challenges |

Note. CFIR = Consolidated Framework for Implementation Research. Themes and illustrative codes were derived from participant feedback and organized using CFIR domains and constructs. The cross-cutting theme captures dyadic experiences spanning multiple CFIR domains.

### Innovation

#### Design

Participants valued the combination of gentle Tai Chi movements, music, instructor demonstrations, and home practice videos. Music was generally perceived as a positive component of the intervention, with most participants who commented on music expressing a preference for practicing with it, although no preferences for specific types of music were reported. Participants described music as relaxing and helpful for following movement sequences. One caregiver explained, “Music is very helpful because it was easier to follow along like with the video, it kind of queued us what to do next.” (Caregiver). Participants perceived that the videos that demonstrated movements from different perspectives also supported home practice, particularly when PLWD experienced difficulty distinguishing left- and right-sided movements.

#### Complexity and Adaptability

Learning and remembering movement sequences, particularly when coordinating upper- and lower-body movements, presented challenges. Participants recommended slower instruction, additional repetition, simplified sequences, and a longer intervention period. One PLWD described the importance of repetition: “Things that I learned the past are here things that I’ll learn now, they go away too fast, I have to repeat and repeat and repeat” (PLWD). A caregiver of a person with severe dementia suggested maintaining a consistent sequence rather than introducing additional movements: “I think that it would be best suited if you taught us one thing and we just stayed with that one thing” (Caregiver).

#### Fitbit Usability

Participants appreciated Fitbit features for monitoring steps, heart rate, and sleep patterns. Some caregivers used the devices to monitor PLWD activity and sleep, while others reported increased awareness of their own health behaviors. However, usability challenges included difficulty charging the device, inconsistent wearing, and uncertainty about the accuracy or interpretation of recorded data. One caregiver noted, “I think my mom had trouble charging it, like putting on the charger correctly.” (Caregiver).

### Outer Setting

#### Local Conditions

Community accessibility, particularly transportation and proximity to the intervention location, are important for participants. Participants highlighted the importance of convenient community-based locations to facilitate attendance.

#### Partnerships and Connections

Participants valued opportunities to access dementia-related activities through established community organizations. Some suggested expanding outreach and offering similar programs at additional locations. One caregiver recommended “more public service announcements maybe on TV, radio” (Caregiver).

### Inner Setting

#### Compatibility and Available Resources

The senior center was generally viewed as a comfortable and appropriate location for group exercise. However, participants identified the importance of adequate space, small class sizes, and individualized instructional assistance. One caregiver noted, “I think the class sizes were nice because it was small, so you could do for individual instruction” (Caregiver). Another suggested that a larger exercise space would be beneficial. Home practice videos provided additional opportunities to review movements outside scheduled sessions.

#### Supportive Learning Environment

Participants valued individualized instructional assistance and demonstrations that accommodated different cognitive and physical abilities. One caregiver emphasized the value of “an assistant to help out during the class” (Caregiver), particularly for participants requiring additional attention and guidance. Learning alongside others also contributed to a supportive group environment.

### Individuals

#### Perceived Physical and Psychological Benefits

Participants described perceived improvements in balance, breathing, relaxation, concentration, and emotional well-being. One caregiver compared Tai Chi favorably with other exercise, explaining, “I just felt more calm when I did the Tai chi.” (Caregiver). A PLWD similarly reported, “You learn how to breathe, like, to walk, you know? That really improves a lot of balance.” (PLWD). These perceived benefits contributed to favorable intervention experiences and interest in continued participation.

#### Motivation

Participants were motivated by expectations of improved balance, mobility, relaxation, and general well-being. Several expressed interest in continuing Tai Chi after the study. Fitbit self-monitoring provided additional motivation for some caregivers by increasing awareness of daily activity. One caregiver explained, “It motivates you to keep get moving… it Motivates me to move more.” (Caregiver). Another reported using low daily step counts reported by the device as encouragement to be more active the following day. Participants recommended longer program duration, more frequent sessions, and flexible scheduling to accommodate interruptions. One caregiver said: “If things happen, we could come back and catch up and keep going” (Caregiver).

#### Need, Capability, and Participation Barriers

Cognitive and physical limitations, health conditions, and caregiving demands influenced participation and engagement. PLWD with greater cognitive impairment required more frequent cueing, demonstrations, and individualized assistance. One caregiver explained, “She wouldn’t do it unless I did it with her because she still was… she didn’t know how to follow the… directions” (Caregiver). Health-related interruptions also affected participation. As another caregiver explained, “Unfortunately for us, because we took time off and then he got sick. That’s what cut us off” (Caregiver). These findings highlighted the importance of adapting intervention delivery to participants’ cognitive, physical, and caregiving needs.

### Implementation Process

#### Engaging

Caregiver encouragement, shared exercise, and instructor support facilitated participation. Dyadic participation was particularly important for PLWD requiring assistance with initiating or following movements. One caregiver explained, “I think it was helpful to actually do it together for my mom, because otherwise she wouldn’t do it” (Caregiver). However, providing assistance, especially for people with advanced dementia, could interfere with caregivers’ own engagement. One caregiver reported difficulty learning the movements because he was “too busy worrying about her” (Caregiver).

### Reflecting and Evaluating

Participants generally expressed satisfaction with the intervention and recommended longer program duration, more frequent sessions, additional repetition, and continued access to home practice videos. Suggestions also included offering more individualized assistance for people with advanced dementia, improving instructional video presentation, and expanding community-based access. Continued access to home practice videos was valued because participants could pause, replay, and review movements at their own pace.

### Cross-Cutting Theme

One cross-cutting themes, representing broader patterns spanning multiple CFIR domains, emerged from participants’ experiences: dyadic participation and social connectedness.

### Dyadic Participation and Social Connectedness

Exercising together offered opportunities for shared activities, mutual encouragement, and social interaction. However, dyadic participation also introduced competing demands when caregivers needed to supervise or assist PLWD. One caregiver explained, “For the caregiver it would be beneficial to be separate but… it was easier for me for her and I to do it together.” (Caregiver). Another caregiver preferred additional assistance so that both members of the dyad could benefit independently. Group participation also provided opportunities to connect with families experiencing similar caregiving challenges. As one caregiver explained, “It’s much better when we’re with our people, our situation because we understand what’s going on.” (Caregiver). These findings suggested the value of flexible dyadic participation and supportive group-based delivery.

### Mixed Methods Integration

Quantitative and qualitative findings were integrated using a convergent mixed-methods approach to better understand the feasibility and acceptability of the Community-Based Dyadic Tai Chi with Music (CDTM) program. Quantitative findings demonstrated rapid recruitment through a community partnership, 100% retention, acceptable attendance, and promising improvements in physical function, exercise self-efficacy, fear of falling, and perceived health. Attendance varied across participants, with lower attendance among those with greater cognitive impairment.

Qualitative findings provided context for these quantitative results. Participants attributed perceived physical and emotional improvements to the calming effects of Tai Chi and music, supportive instructor guidance, and opportunities for shared participation with caregivers. Caregivers described memory impairment, difficulty learning new movement sequences, competing caregiving responsibilities, and health fluctuations as factors influencing attendance and home practice, particularly among participants with greater cognitive impairment. Participants also recommended slower instructional progression, increased repetition, simplified movement sequences, dementia stage-specific adaptations, and continued caregiver involvement to enhance future program delivery.

Together, the quantitative and qualitative findings demonstrated convergence in several areas. Improvements observed in physical function and caregiver outcomes were consistent with participants’ perceptions of enhanced balance, mobility, relaxation, confidence, and well-being, while qualitative findings complemented the quantitative results by explaining variations in engagement and identifying participant-derived recommendations for future implementation (e.g., more convenient locations).

## DiscussionsPrincipal Findings

This mixed-methods pilot study demonstrated the feasibility of recruiting and retaining dementia care dyads for a community-based Tai Chi with Music intervention through an established community partnership. Although all five dyads completed the study, intervention attendance and home practice varied, particularly among participants with greater cognitive impairment and health-related challenges. Descriptive quantitative findings showed favorable changes in selected physical and psychosocial outcomes in both members of the dyads, while qualitative findings indicated favorable intervention experiences and identified practical strategies for improving delivery. Key considerations for future implementation include simplified and repeated instruction, individualized support, flexible participation, and balancing caregiver assistance with opportunities for both members of the dyad to engage in exercise.

### Feasibility, Adherence, and Community Partnership

Our study demonstrated rapid recruitment and complete retention of dementia care dyads through an established community partnership. Of seven referred dyads, five eligible dyads enrolled within one week, and all completed follow-up assessments (100% retention). Previous dyadic Tai Chi studies have reported variable retention, including 38% intervention-group attrition in a simplified 10-step Tai Chi study involving 26 dyads^33^ and 86.4% completion among PLWD in a Positive Emotion–Motivated Tai Chi study involving 22 dyads.^32^ Although direct comparisons are limited by differences in study design and sample size, our findings highlight the potential value of trusted community organizations in facilitating recruitment and retention.

Our study also provided important insights into intervention adherence. Overall attendance was 65%, reaching 79.2% among dyads involving PLWD with mild-to-moderate cognitive impairment. Qualitative findings identified health-related interruptions, difficulties following movements, and caregiving responsibilities as factors influencing attendance and home practice, consistent with previous qualitative and adherence studies.^26,27,65^ These findings suggest that flexible scheduling, individualized assistance, and accessible home-practice resources may further support sustained participation. These findings also suggest that a sustainable program available in the community, allowing participants to resume sessions after health-related or other interruptions may help accommodate the unpredictable health and caregiving demands of dementia care dyads, supporting more consistent participation and benefits over timeThe community senior center also emerged as an important implementation setting. Participants described the familiar, accessible environment as welcoming and comfortable and valued opportunities for social interaction. These findings suggest that embedding dementia wellness programs within existing community services may reduce participation barriers and facilitate future dissemination. Nevertheless, transportation needs, caregiver availability, and scheduling constraints remained relevant. Future studies should examine whether community-based delivery improves recruitment efficiency, representativeness, and sustained engagement across larger and more diverse populations.

### Preliminary Physical and Psychosocial Outcomes

Although this pilot study was not designed to evaluate efficacy, the changes in health outcomes showed favorable impacts in physical function and fear of falling among persons living with dementia, as well as physical function and exercise self-efficacy among caregivers. These findings were complemented by qualitative reports of perceived improvements in balance, relaxation, concentration, and emotional well-being [need references]. Given the small sample and absence of a comparison group, these observations should be interpreted as preliminary signals rather than evidence of intervention effectiveness.^66^

Previous dyadic Tai Chi studies have reported mixed physical and psychosocial outcomes. The Positive Emotion–Motivated Tai Chi study found improvements in unipedal stance, whereas early improvements in Timed Up and Go (TUG) performance were not statistically significant at the end of the 16-week intervention.^32^ Similarly, a 20-week randomized controlled trial found no significant improvement in its primary mobility outcome among PLWD, although exploratory findings suggested improved quality of life and fewer falls; the fall-rate finding was sensitive to an outlier.^34^ Together, these findings suggest that potential benefits may differ across functional and psychosocial domains and that intervention duration, intensity, and intervention components may all influence the outcomes. Future studies standardizing the intervention characteristics, such as dose, frequency and components may be warranted.

The present study also assessed outcomes among caregivers rather than considering them solely as intervention facilitators. Caregiver physical function and exercise self-efficacy showed favorable descriptive changes, although other psychosocial outcomes varied. This contrasts with the TACIT trial, in which caregivers assigned to Tai Chi demonstrated worse timed up and go performance at follow-up.^34^ Differences in intervention duration, caregiver involvement, baseline functioning, and outcome measures may contribute to variation across studies, but these explanations remain speculative. Future trials should prespecify outcomes for both dyad members and examine whether caregiver responsibilities during sessions influence their own exercise exposure and health outcomes.

Music may have contributed to participants’ favorable experiences. Qualitative findings suggested that music supported relaxation, concentration, enjoyment, and movement rhythm. These observations are consistent with the proposed role of music and rhythmic cues in supporting engagement in dementia care.^67,68^ However, because music was integrated into all sessions and the study lacked a comparison condition, its independent contribution to adherence or clinical outcomes cannot be determined. Future research could examine whether music-enhanced instruction offers additional benefits beyond Tai Chi alone.

### Dyadic Participation and Cognitive Impairment

Our study identified potential differences in participation according to cognitive impairment. Attendance was higher among dyads involving PLWD with mild-to-moderate impairment (79.2%), while participants with greater cognitive limitations experienced more heal-related interruptions or caregiver challenges according to qualitative data. Although previous dyadic Tai Chi studies have included individuals with varying levels of impairment, evidence on appropriate adaptations for more advanced dementia remains limited.^35^ Our findings suggest that simplified movements, repeated demonstrations, and individualized assistance may be particularly important for these participants. However, the small sample prevents conclusions about differences by dementia severity.

The qualitative findings further indicated that dyadic participation promoted mutual encouragement, caregiver assistance, and social connection. However, caregivers sometimes prioritized assisting PLWD over their own exercise participation, particularly when cognitive impairment was more pronounced.

These findings are consistent with previous dyadic Tai Chi studies identifying caregiver encouragement and social interaction as facilitators, while also highlighting challenges in balancing caregiver support with independent participation.^27,33^ A recent scoping review found that caregiver roles varied considerably across dyadic Tai Chi interventions, with only 40% targeting the dyad as the unit of outcome.^35^ Our findings further suggest that future programs should clearly define caregiver roles and provide additional instructional support as needed for dyads based intervention so that both members can participate meaningfully. The findings also suggest that a single dyadic intervention format may not adequately address the diverse needs of PLWD and their caregivers. Future programs may benefit from offering flexible participation formats, including dyadic sessions that promote shared engagement, caregiver-focused sessions that support caregivers’ own physical and psychological well-being, and PLWD-focused sessions with dementia-adapted instruction and individualized assistance.^69,70^ The appropriateness of these formats may depend on cognitive functioning, caregiver burden, participant preferences, and available support. Future studies should evaluate their feasibility, acceptability, and potential benefits for both members of the dyad.

### Implementation Factors and Future Strategies

Our study identified several barriers to sustained participation, including movement complexity, health-related interruptions, competing caregiving demands, and challenges with home practice. These findings are consistent with previous dyadic Tai Chi studies reporting difficulties with movement confidence, unexpected health problems, and maintaining home practice.^26,33^ By mapping inductively developed qualitative themes to CFIR, our study provided a structured understanding of how intervention characteristics, community resources, participant capabilities, and implementation processes shaped engagement.

To improve future implementation, our findings suggest several practical modifications to the CDTM program. First, instruction could be adapted through simplified movement sequences, slower progression, greater repetition, and individualized assistance to accommodate varying levels of cognitive impairment. Second, a sustained, community-based Tai Chi program with flexible opportunities to pause and resume participation could better accommodate health-related interruptions and changing caregiving demands.

Third, home practice videos and Fitbit self-monitoring could be refined through simplified instructions and accessible technology support. Finally, flexible participation formats, including dyadic, PLWD-focused, and caregiver-focused sessions, could better address the distinct needs and preferences of both members of the dyad. These participant-informed strategies provide a practical direction for refining CDTM and warrant further evaluation for feasibility, acceptability, and sustained engagement.

### Strengths and Limitations

This study has several strengths. First, the mixed-methods design provided complementary quantitative and qualitative evidence regarding both intervention outcomes and implementation processes. Second, the study was conducted through a successful academic-community partnership, enhancing ecological validity and demonstrating the feasibility of implementing the intervention within an existing community senior center. Third, objective measures of physical function were complemented by participants’ lived experiences, allowing quantitative findings to be interpreted within the context of participant perspectives.

Several limitations should be considered when interpreting these findings. First, the small sample, short study duration, and absence of a control group limit interpretation of pre-post changes. Second, the study may have selection bias, since participants were recruited through a single established caregiver program. Families willing and able to enroll may differ from those facing greater barriers to participation.^71^ Third, although the intervention was originally designed for people with mild-to-moderate dementia, two participants demonstrated severe cognitive impairment with baseline MMSE. While retaining these participants provided valuable implementation insights, future trials should incorporate objective cognitive screening before enrollment to ensure consistent eligibility criteria. Finally, participants were recruited through a single community partner, which may limit generalizability to other community settings and populations.

## Conclusion

This mixed-methods pilot study demonstrated the promising feasibility for recruiting and retaining dementia care dyads in a community-based Tai Chi with Music program, although attendance, home practice, and wearable engagement varied. Although participants generally reported favorable intervention experiences and preliminary improvements were observed in selected physical and psychosocial outcomes, attendance, home practice, and Fitbit engagement varied across dyads. Health-related disruptions, cognitive difficulties in learning movement sequences, and competing caregiving responsibilities emerged as important implementation challenges. Dyadic participation facilitated engagement among people living with dementia but sometimes limited caregivers’ ability to participate fully. These findings highlight the need for slower instructional progression, greater repetition, individualized assistance, and flexible participation strategies tailored to cognitive functioning and caregiving needs. Importantly, our findings suggest that future programs may benefit from flexible participation formats tailored to the needs of PLWD, caregivers, and dyads, rather than relying exclusively on a dyadic approach. Future studies should evaluate the feasibility and acceptability of these tailored approaches before examining their effectiveness in larger randomized controlled trials.

## Data Availability

All data produced in the present study are available upon reasonable request to the authors

## Acknowledgments

The authors thank all participants for taking part in the study and sharing their experiences. We also thank the WellMed Charitable Foundation Caregiver Program for its partnership in recruiting participants and delivering the intervention in the community. We thank research assistants Emma Blackmon for her help with data collection and Mila Matye and Chris Devries for their contributions to qualitative data analysis.

## Author Contributions

YD contributed to conceptualization, methodology, investigation, including participant recruitment and intervention implementation, data analysis, community engagement, supervision, and project administration, and wrote the original draft. BC contributed to quantitative data analysis. KM and ZY contributed to conceptualization and methodology. SS contributed to data collection. JL and JK contributed to manuscript development. CS and CR contributed to participant recruitment, community engagement, and coordination of intervention implementation. All authors reviewed and edited the manuscript and approved the final version.

## Ethical Considerations

This study was approved by the Institutional Review Board of UT Health San Antonio. All study procedures were conducted in accordance with applicable institutional ethical guidelines.

## Consent to Participate

Family caregivers provided written consent for their own participation. Participants living with dementia signed for themselves when caregivers indicated they could. Otherwise, caregivers signed as surrogates, indicating that they believed the participant would choose to take part if able to decide and that participation was in the participant’s best interest. No separate formal assent procedure was used.

## Data Availability

The datasets generated and analyzed during this study are not publicly available due to privacy and confidentiality considerations involving people living with dementia and their family caregivers. De-identified data may be available from the corresponding author upon reasonable request.

## References

1. Frisoni GB, Hansson O, Nichols E, et al. New landscape of the diagnosis of Alzheimer’s disease. *Lancet (London*, England). 2025;406(10510):1389–1407.

2. Fang M, Hu J, Weiss J, et al. Lifetime risk and projected burden of dementia. Nature Medicine. 2025;31(3):772–776.

3. Schlegel P. Health benefits of air biking: a systematic review. Journal of Sport and Health Research. 2022;14(3).

4. Serrano-Pozo A, Escott-Price V, Grinberg LT, et al. Alzheimer’s disease. Lancet (London, England). 2026;407(10544):2241–2262.

5. Liu W, Deng W, Gong X, Ou J, Yu S, Chen S. Global burden of Alzheimer’s disease and other dementias in adults aged 65 years and over, and health inequality related to SDI, 1990-2021: analysis of data from GBD 2021. BMC Public Health. 2025;25(1):1256.

6. Qin R, Zhao H, Gao H, Liu H. Global trends in Alzheimer’s disease and other dementias: A comprehensive analysis of incidence, socio-demographic variations, and future projections. PloS one. 2025;20(12):e0338018.

7. Alb’ool B, Abu Khait A. The presence and severity of neuropsychiatric symptoms and their association with quality of life among patients with dementia. Cognitive neuropsychiatry. 2023;28(4):307–325.

8. Hobson N, Dupuis SL, Giangregorio LM, Middleton LE. Perceived Facilitators and Barriers to Exercise Among Older Adults With Mild Cognitive Impairment and Early Dementia. Journal of aging and physical activity. 2020;28(2):208–218.

9. Singleton D, Mukadam N, Livingston G, Sommerlad A. How people with dementia and carers understand and react to social functioning changes in mild dementia: a UK-based qualitative study. BMJ open. 2017;7(7):e016740.

10. van Alphen HJ, Hortobágyi T, van Heuvelen MJ. Barriers, motivators, and facilitators of physical activity in dementia patients: A systematic review. Arch Gerontol Geriatr. 2016;66:109–118.

11. Sörensen S, Duberstein P, Gill D, Pinquart M. Dementia care: mental health effects, intervention strategies, and clinical implications. The Lancet Neurology. 2006;5(11):961–973.

12. Bayliss K, Shield T, Wearden A, et al. Understanding what affects psychological morbidity in informal carers when providing care at home for patients at the end of life: a systematic qualitative evidence synthesis. Health and social care delivery research. 2023;13(8):1–53.

13. Du Y, Paiva K, Cebula A, et al. Diabetes-Related Topics in an Online Forum for Caregivers of Individuals Living With Alzheimer Disease and Related Dementias: Qualitative Inquiry. Journal of medical Internet research. 2020;22(7):e17851.

14. Mehling WE, Scott TM, Duffy J, et al. Dyadic Group Exercises for Persons with Memory Deficits and Care Partners: Mixed-Method Findings from the Paired Preventing Loss of Independence through Exercise (PLIÉ) Randomized Trial. Journal of Alzheimer’s disease : JAD. 2020;78(4):1689–1706.

15. Teri L, Logsdon RG, McCurry SM, Pike KC, McGough EL. Translating an Evidence-based Multicomponent Intervention for Older Adults With Dementia and Caregivers. The Gerontologist. 2020;60(3):548–557.

16. Demurtas J, Schoene D, Torbahn G, et al. Physical Activity and Exercise in Mild Cognitive Impairment and Dementia: An Umbrella Review of Intervention and Observational Studies. Journal of the American Medical Directors Association. 2020;21(10):1415–1422.e1416.

17. Yan J, Li X, Guo X, et al. Effect of Multicomponent Exercise on Cognition, Physical Function and Activities of Daily Life in Older Adults With Dementia or Mild Cognitive Impairment: A Systematic Review and Meta-analysis. Archives of physical medicine and rehabilitation. 2023;104(12):2092–2108.

18. Tupling OL, Neudorf B, Haghverdian S, Keller HH, McAiney C, Middleton LE. The feasibility of the virtually delivered dementia lifestyle intervention for getting healthy together (DELIGHT) program for people living with dementia and their family/friend care partners. PloS one. 2025;20(8):e0328901.

19. Lee DA, Haines TP, Callisaya ML, Hill KD. A Scalable Program for Improving Physical Activity in Older People with Dementia Including Culturally and Linguistically Diverse (CALD) Groups Who Receive Home Support: A Feasibility Study. International journal of environmental research and public health. 2023;20(4).

20. Liu DM, Wang L, Huang LJ. Tai Chi Improves Cognitive Function of Dementia Patients: A Systematic Review and Meta-analysis. Alternative therapies in health and medicine. 2023;29(1):90–96.

21. Zhou C. Effect of Tai Chi combined with music therapy on the cognitive function in older adult individuals with mild cognitive impairment. Front Public Health. 2025;13:1475863.

22. Chen W, Li M, Li H, Lin Y, Feng Z. Tai Chi for fall prevention and balance improvement in older adults: a systematic review and meta-analysis of randomized controlled trials. Frontiers in public health. 2023;11:1236050.

23. Huang CY, Mayer PK, Wu MY, Liu DH, Wu PC, Yen HR. The effect of Tai Chi in elderly individuals with sarcopenia and frailty: A systematic review and meta-analysis of randomized controlled trials. Ageing Res Rev. 2022;82:101747.

24. Xu F, Soh KG, Chan YM, Bai XR, Qi F, Deng N. Effects of tai chi on postural balance and quality of life among the elderly with gait disorders: A systematic review. PloS one. 2023;18(9):e0287035.

25. Zhong D, Li J, Yang H, et al. Tai Chi for Essential Hypertension: a Systematic Review of Randomized Controlled Trials. Current hypertension reports. 2020;22(3):25.

26. Barrado-Martín Y, Heward M, Polman R, Nyman SR. Acceptability of a Dyadic Tai Chi Intervention for Older People Living With Dementia and Their Informal Carers. Journal of aging and physical activity. 2019;27(2):166–183.

27. Barrado-Martín Y, Heward M, Polman R, Nyman SR. Adherence to the Class-Based Component of a Tai Chi Exercise Intervention for People Living With Dementia and Their Informal Carers. Journal of aging and physical activity. 2021;29(5):721–734.

28. Liu JYW, Kwan RYC, Lai CK, Hill KD. A simplified 10-step Tai-chi programme to enable people with dementia to improve their motor performance: a feasibility study. Clinical rehabilitation. 2018;32(12):1609–1623.

29. Nyman SR, Hayward C, Ingram W, et al. A randomised controlled trial comparing the effectiveness of tai chi alongside usual care with usual care alone on the postural balance of community-dwelling people with dementia: protocol for the TACIT trial (TAi ChI for people with demenTia). BMC Geriatr. 2018;18(1):263.

30. Wayne PM, Walsh JN, Taylor Piliae RE, et al. Effect of Tai Chi on cognitive performance in older adults: Systematic review and meta Analysis. Journal of the American Geriatrics Society. 2014;62(1):25–39.

31. Cai Z, Jiang W, Yin J, Chen Z, Wang J, Wang X. Effects of Tai Chi Chuan on Cognitive Function in Older Adults with Cognitive Impairment: A Systematic and Meta-Analytic Review. Evidence-based complementary and alternative medicine : eCAM. 2020;2020:6683302.

32. Yao L, Giordani BJ, Algase DL, You M, Alexander NB. Fall risk-relevant functional mobility outcomes in dementia following dyadic tai chi exercise. Western Journal of Nursing Research. 2013;35(3):281–296.

33. Liu JYW, Kwan RYC, Lai CK, Hill KD. A simplified 10-step Tai-chi programme to enable people with dementia to improve their motor performance: a feasibility study. Clinical rehabilitation. 2018;32(12):1609–1623.

34. Nyman SR, Ingram W, Sanders J, et al. Randomised Controlled Trial Of The Effect Of Tai Chi On Postural Balance Of People With Dementia. Clinical interventions in aging. 2019;14:2017–2029.

35. Zhang Y, Ngai FW, Liang J, et al. Roles and engagement levels of caregivers during dyadic Tai Chi interventions: A scoping review. Complementary therapies in medicine. 2026;98:103350.

36. Lin TH, Liao YC, Tam KW, Chan L, Hsu TH. Effects of music therapy on cognition, quality of life, and neuropsychiatric symptoms of patients with dementia: A systematic review and meta-analysis of randomized controlled trials. Psychiatry research. 2023;329:115498.

37. Du Y, Wei GX, He Y, et al. Current Evidence of the Application of Music in Tai Chi Exercise: Scoping Review. Asian/Pacific Island nursing journal. 2024;8:e60104.

38. Casanova-Rodríguez D, Ranchal-Sánchez A, Rodríguez RB, Jurado-Castro JM. Aerobic Exercise Prescription for Pain Reduction in Fibromyalgia: A Systematic Review and Meta-Analysis. *European journal of pain (London*, England). 2025;29(2):e4783.

39. Cutrufello PT, Benson BA, Landram MJ. The effect of music on anaerobic exercise performance and muscular endurance. The Journal of sports medicine and physical fitness. 2020;60(3):486–492.

40. Edworthy J, Waring H. The effects of music tempo and loudness level on treadmill exercise. Ergonomics. 2006;49(15):1597–1610.

41. Kim GS, Kim N, Park MK, Kim L, Lee JJ, Yang S. Effects of exercise with music in frail older adults: a systematic review and meta-analysis. BMJ open. 2025;15(4):e095602.

42. Terry PC, Karageorghis CI, Curran ML, Martin OV, Parsons-Smith RL. Effects of music in exercise and sport: A meta-analytic review. Psychological bulletin. 2020;146(2):91–117.

43. Du Y, Roberts P, Liu W. Facilitators and Barriers of Tai Chi Practice in Community-Dwelling Older Adults: Qualitative Study. Asian/Pacific Island nursing journal. 2023;7:e42195.

44. Du Y, Roberts P, Xu Q. The Effects of Tai Chi Practice With Asynchronous Music on Compliance and Fall-Related Risk Factors in Middle-Aged and Older Women: A Pilot Study. Journal of Holistic Nursing. 2017;35(2):142–150.

45. Golden SD, McLeroy KR, Green LW, Earp JAL, Lieberman LD. Upending the social ecological model to guide health promotion efforts toward policy and environmental change. In. Vol 42: Sage Publications Sage CA: Los Angeles, CA; 2015:8S–14S.

46. Du Y, Patel N, Hernandez A, et al. Examining the delivery of a tailored Chinese mind-body exercise to low-income community-dwelling older Latino individuals for healthy aging: feasibility and acceptability study. JMIR Formative Research. 2022;6(9):e40046.

47. Roberts P, Du Y, Xu Q. The Effects of T’ai Chi with Asynchronous Music on the Health of Older Women: A Pilot Study. Alternative & Complementary Therapies. 2017;23(1):14–19.

48. City of San Antonio Department of Human Services. Senior Services: Alicia Treviño López Senior Center. https://www.sa.gov/Directory/Departments/DHS/Senior-Services/Senior-Centers/Locations/Alicia-Trevino-Lopez. Published 2026. Accessed.

49. Du Y, Roberts P, Xu Q. The Effects of Tai Chi Practice With Asynchronous Music on Compliance and Fall-Related Risk Factors in Middle-Aged and Older Women: A Pilot Study. *Journal of holistic nursing : official journal of the American Holistic Nurses’* Association. 2017;35(2):142–150.

50. Riskowski J, Hagedorn T, Dufour A, Hannan M. Functional foot symmetry and its relation to lower extremity physical performance in older adults: the Framingham Foot Study. Journal of biomechanics. 2012;45(10):1796–1802.

51. McCabe D, Shelkey M, Wallace Kazer M. Katz index of independence in activities of daily living (adl). Director. 2019;8(2):1–2.

52. Graf C. The Lawton instrumental activities of daily living (IADL) scale. Medsurg Nurs. 2009;18(5):315–316.

53. Government of the Northwest Territories. Healthy eating assessment. https://www.hss.gov.nt.ca/sites/hss/files/resources/healthy-eating-assessment.pdf. Published 2017. Accessed.

54. Folstein MF, Folstein SE, McHugh PR. “Mini-mental state”: a practical method for grading the cognitive state of patients for the clinician. Journal of psychiatric research. 1975;12(3):189–198.

55. Logsdon RG, Gibbons LE, McCurry SM, Teri L. Assessing quality of life in older adults with cognitive impairment. Psychosomatic medicine. 2002;64(3):510–519.

56. Jones C, Sung B, Moyle W. Engagement of a Person with Dementia Scale: Establishing content validity and psychometric properties. Journal of advanced nursing. 2018;74(9):2227–2240.

57. Yardley L, Beyer N, Hauer K, Kempen G, Piot-Ziegler C, Todd C. Development and initial validation of the Falls Efficacy Scale-International (FES-I). Age and ageing. 2005;34(6):614–619.

58. Resnick B, Jenkins LS. Testing the reliability and validity of the self-efficacy for exercise scale. Nursing research. 2000;49(3):154–159.

59. Kroenke K, Spitzer RL, Williams JB. The PHQ 9: validity of a brief depression severity measure. Journal of general internal medicine. 2001;16(9):606–613.

60. Graessel E, Berth H, Lichte T, Grau H. Subjective caregiver burden: validity of the 10-item short version of the Burden Scale for Family Caregivers BSFC-s. BMC geriatrics. 2014;14(1):23.

61. Ware JE, Kosinski M, Keller SD. A 12-Item Short-Form Health Survey: construction of scales and preliminary tests of reliability and validity. Medical care. 1996;34(3):220–233.

62. Golden SD, Earp JAL. Social ecological approaches to individuals and their contexts: twenty years of health education & behavior health promotion interventions. Health education & behavior. 2012;39(3):364–372.

63. Lochmiller CR. Conducting thematic analysis with qualitative data. The qualitative report. 2021;26(6):2029–2044.

64. Damschroder LJ, Reardon CM, Widerquist MAO, Lowery J. The updated Consolidated Framework for Implementation Research based on user feedback. Implementation science. 2022;17(1):75.

65. Hancox JE, van der Wardt V, Pollock K, Booth V, Vedhara K, Harwood RH. Factors influencing adherence to home-based strength and balance exercises among older adults with mild cognitive impairment and early dementia: Promoting Activity, Independence and Stability in Early Dementia (PrAISED). PLoS One. 2019;14(5):e0217387.

66. Beets MW, von Klinggraeff L, Weaver RG, Armstrong B, Burkart S. Small studies, big decisions: the role of pilot/feasibility studies in incremental science and premature scale-up of behavioral interventions. Pilot and Feasibility Studies. 2021;7(1):173.

67. Edwards E, St Hillaire-Clarke C, Frankowski DW, et al. NIH Music-Based Intervention Toolkit: Music-Based Interventions for Brain Disorders of Aging. Neurology. 2023;100(18):868–878.

68. van der Steen JT, van der Wouden JC, Methley AM, Smaling HJA, Vink AC, Bruinsma MS. Music-based therapeutic interventions for people with dementia. The Cochrane database of systematic reviews. 2025;3(3):Cd003477.

69. Doyle KL, Toepfer M, Bradfield AF, et al. Systematic Review of Exercise for Caregiver-Care Recipient Dyads: What Is Best for Spousal Caregivers-Exercising Together or Not at All? The Gerontologist. 2021;61(6):e283–e301.

70. Wang S, Fei Y, Liu YWJ, et al. ’Doing it together?’ A dyadic qualitative study of perceptions, facilitators, barriers and expectations for physical activity in dementia. Age Ageing. 2026;55(8).

71. Wyman DL, Butler L, Bright P, Morgan-Trimmer S, Budgett J, Cooper C. A systematic review of process evaluations for psychosocial interventions designed to improve the wellbeing and quality of life of community-dwelling people with dementia and their carers. International journal of geriatric psychiatry. 2022;37(12).

